# An ultra-low input, ultra-high sensitivity tumor-informed WGS-based minimal residual disease assay for solid tumors

**DOI:** 10.64898/2026.12.21.26370687

**Authors:** Melanie Lou, Eddie Ho, Seng Lor Saelee, Gladys Garcia-Montoya, Harpreet Kaur, Steven Ngo, Jordan Snyder, Nathalia Graf Grachet, Hosseinali Asgharian, Michelle Harwood, Yue Wang, Miroslav Kukricar, Sayed Mohammadebrahim Sahraeian, Pui Mun Wong, Lakshmi Narayanan Lakshmanan, Ting Qi, Denis Odinokov, Yi Ting Lau, Anna Gan Hwee Hsia, Polly Poon Suk Yean, Andrea Teh Xin Yi, Nicole Ye Pyone Hnin, Lan Ying Wang, Guat Tin Tan, Aaron Tan, Yoon Sim Yap, Daniel Tan, Iain Tan, Marghoob Mohiyuddin, Jo-Anne Penkler, Anders Skanderup, Sowmi Utiramerur, Dinesh Kumar

## Abstract

Detecting minute quantities of residual cancer, particularly sparse circulating tumor DNA (ctDNA) fragments for minimal residual disease (MRD) presents a significant challenge. A tumor-informed somatic single nucleotide variant tracking MRD assay, leveraging the extensive genomic information provided by whole genome sequencing (WGS), allows for the high-resolution detection of such residual cancer following definitive treatment. Here we demonstrate the capability to accurately identify MRD using only 2ng of cell-free DNA (cfDNA) down to a tumor fraction of 10^-5^ — equivalent to detecting a single ctDNA fragment within a background of 100,000 normal DNA fragments in plasma. In 55 neat cancer plasma samples, the assay achieved an overall sensitivity of 93% (51/55, 95% CI: 82.4–98.0%) at ∼95% specificity. Using an in vitro plasma-in-plasma dilution series, the assay maintained sensitivities of 70% (CRC) and 54% (lung) at a tumor fraction of 0.001%, at specificities of 95% and 97%, respectively. This sensitivity has been validated by 40x WGS analysis of colorectal cancer and non-small cell lung cancer patients, utilizing what is, to our knowledge, the largest *in vitro*, plasma-in-plasma dilution data set created to mimic real-world cancer sample complexity. Our results highlight the potential of this methodology as a noninvasive liquid biopsy technique for cancer detection and monitoring.

## Introduction

Minimal residual disease (MRD) refers to the small number of cancer cells that persist after curative-intent therapy or surgery and are often undetectable by conventional imaging or histopathological techniques^1–7^. MRD is clinically significant due to its association with patient outcome: MRD-positive patients typically have poorer prognosis (higher risk of disease progression and relapse, shorter progression-free and overall survival)^1,6,8–10^. In solid tumors, MRD detection is transforming cancer care beyond post-curative recurrence monitoring^9,11,12^. Across the treatment continuum, MRD assessment quantifies tumor burden to evaluate neoadjuvant response, guide adjuvant and targeted therapies, stratify risk, and optimize clinical trial enrollment^5,6,8,13–16^. MRD tests can also be used as an independent predictor of clinical outcomes such as recurrence rate, progression-free survival, and overall survival^1,5,6,8,9,10^.

Recent advancements in molecular diagnostics have focused on identifying and characterizing MRD at the molecular level through noninvasive liquid biopsy tests^11,15–18^. The molecular biology underlying MRD detection revolves around identifying cancer-specific biomarkers, such as genetic mutations, epigenetic changes, or aberrant protein expressions. Techniques like circulating tumor DNA (ctDNA) analysis offer insights into these molecular changes at a high resolution, allowing for noninvasive detection of tumor-derived materials in peripheral blood^11,15,16^. ctDNA-based MRD tests have shown order of magnitude improvements by reducing the limit of detection (LoD) to 0.001% - 0.0001%^15,16,18^. However, the heterogeneous nature of solid tumors complicates the development of universal MRD biomarkers, as these tumors often contain a diverse set of cells with varying genetic and epigenetic profiles, leading to challenges in reliably detecting MRD across patients and tumor types (Bratman et al.^4^, Shaw et al.^19^, Campbell et al.^20^, Abbosh et al.2, Cibulskis et al.^21^).

Despite significant progress in MRD research, low tumor burden (source of ctDNA) and low abundance of ctDNA (tumor fraction, TF) in plasma samples make isolation and detection challenging, necessitating highly sensitive, specific, and reproducible assays that can reliably distinguish MRD from benign background noise. In order to detect low TF ctDNA, many existing assays have employed deep-targeted sequencing to capture single nucleotide variants (SNVs) from tumor-informed personalized panels or common cancer drivers (Newman et al.^17,18^, Phallen et al.^7^, Thompson et al.^22^, Bratman et al.^4^, Northcott et al.^23^, Labrousse et al.^24^, Sethi et al.^25^).

The number of panel-covered mutations have increased to dozens or hundreds, but many patients with radiographically evident disease also do not show detectable ctDNA by deep targeted sequencing (Abbosh et al.^2^, Phallen et al.^7^) or have an LoD of 0.01% (Sethi et al.^25^). This sensitivity ceiling is related to the small fraction of ctDNA fragments recovered at any particular targeted loci. Even with panels sequenced to depths of tens of thousands of reads per base, a somatic mutation will not be observed if it was not sampled in the limited volume of plasma collected from patients (Meddeb et al.^26^). Other common limitations of panel-based MRD assays include requirement of large amounts of cfDNA (leading to high sample ineligibility rates), complex workflows and long turnaround times.

Multiple studies have demonstrated that detecting somatic mutations in ctDNA within plasma cell-free DNA (cfDNA) allows for noninvasive cancer detection. While these findings establish impressive analytical LoD estimates using in silico contrived data, they may not accurately reflect diagnostic performance in real-world clinical applications (Zviran et al.^15^, Landau et al.^16^). Furthermore, studies that have utilized in vitro data have generally focused on using cell lines and limited datasets in terms of the number of cancer patients, cfDNA contrived samples, technical replicates and healthy negative control samples (Sethi et al.^25^, Northcott et al.^23^, Labrousse et al.^24^). Consequently, the generalizability of their findings for clinical applications in actual cancer patients is limited by these caveats.

Here, we introduce a personalized tumor-informed MRD (tiMRD) assay that leverages tumor, matched-normal and plasma whole genome sequencing (WGS) to overcome the sparsity of ctDNA fragments in low TF settings. By identifying and tracking thousands to tens of thousands of SNVs across the patient’s cancer genome, our tiMRD assay improves signal-to-noise and reduces the per-locus coverage requirement for reliable MRD estimation. The detection limit of our tiMRD assay was assessed using a comprehensive plasma-in-plasma dilution series that mimicked the complexities of real-world samples. Our findings demonstrated that WGS at a mean coverage of 40x provides sufficient resolution for reliable ctDNA detection down to a 0.001% TF or detection of a single ctDNA fragment within a background of 100,000 normal DNA fragments. These results establish the potential of our tiMRD assay detection in solid tumors, achieving a high-sensitivity LoD at this sequencing depth.

## Material and Methods

### Patient Cohort and Sample Collection

In collaboration with the National Cancer Centre of Singapore (NCCS) and the Genome Institute of Singapore (GIS), samples for 55 cancer patients [31 colorectal cancer (CRC), 14 non-small cell lung cancer (LC) and 10 breast cancer (BRA)] and 16 healthy individuals were sourced from the CaLiBRe (Cancer Liquid Biopsies for Real-time diagnostics and early intervention) program in Singapore. This study was approved by the Singhealth Centralised Institutional Review Board under protocols 2018/2795 (CRC), 2018/2963 (LC), 2018/2709 (BRA), and 2019/2401 (Healthy Volunteers). This analytical validation study was not a prospective interventional trial and was therefore not registered in a clinical trial registry. The study protocols are available upon request from the corresponding author, subject to institutional data-sharing policies.

Written informed consent was obtained from all participants prior to sample collection and clinical data for the patients are detailed in Extended Data Table 1. Patient samples were obtained from the CaLiBRe biobank program; the assay analytical validation described in this manuscript, including the plasma-in-plasma dilution series, was performed retrospectively using these previously collected and banked samples. Patients and samples were not selected consecutively or randomly; minor donors for the dilution series were selected via a convenience sampling approach based on tumor fraction and variant count criteria (see “Sample Selection and Tumor Fraction Estimation by Target Enrichment” below), and major (healthy) donors were selected based on plasma volume availability and absence of quality-control concerns. No formal sample size or power calculation was performed a priori; cohort and dilution-series sizes were determined by the availability of patient samples meeting the tumor fraction and variant-count eligibility criteria within the CaLiBRe biobank. As this was a laboratory-based analytical study using existing, previously collected patient samples with no patient contact or interventions, no adverse events are applicable to report. Each patient had matched sets of formalin-fixed, paraffin-embedded (FFPE) tumor tissue, peripheral blood mononuclear cell (PBMC) or buffy coat (BC), and plasma (Fig 1A). Tumor tissue samples were collected from biopsied or resected lung, breast, and colorectal specimens. Independent healthy donor plasma samples were sourced from commercial vendors and randomly divided among four groups for different analytical purposes (Fig 1B). To ensure optimal cfDNA quality, plasma was separated from blood within 2h of venipuncture via a two-stage centrifugation process: 300 × g for 10 min followed by 9,730 × g for 10 min. Samples were shipped overnight on dry ice, and stored at -80°C (plasma, PBMC or BC) or 4°C (FFPE tissue) until further processing.

**Figure 1.**
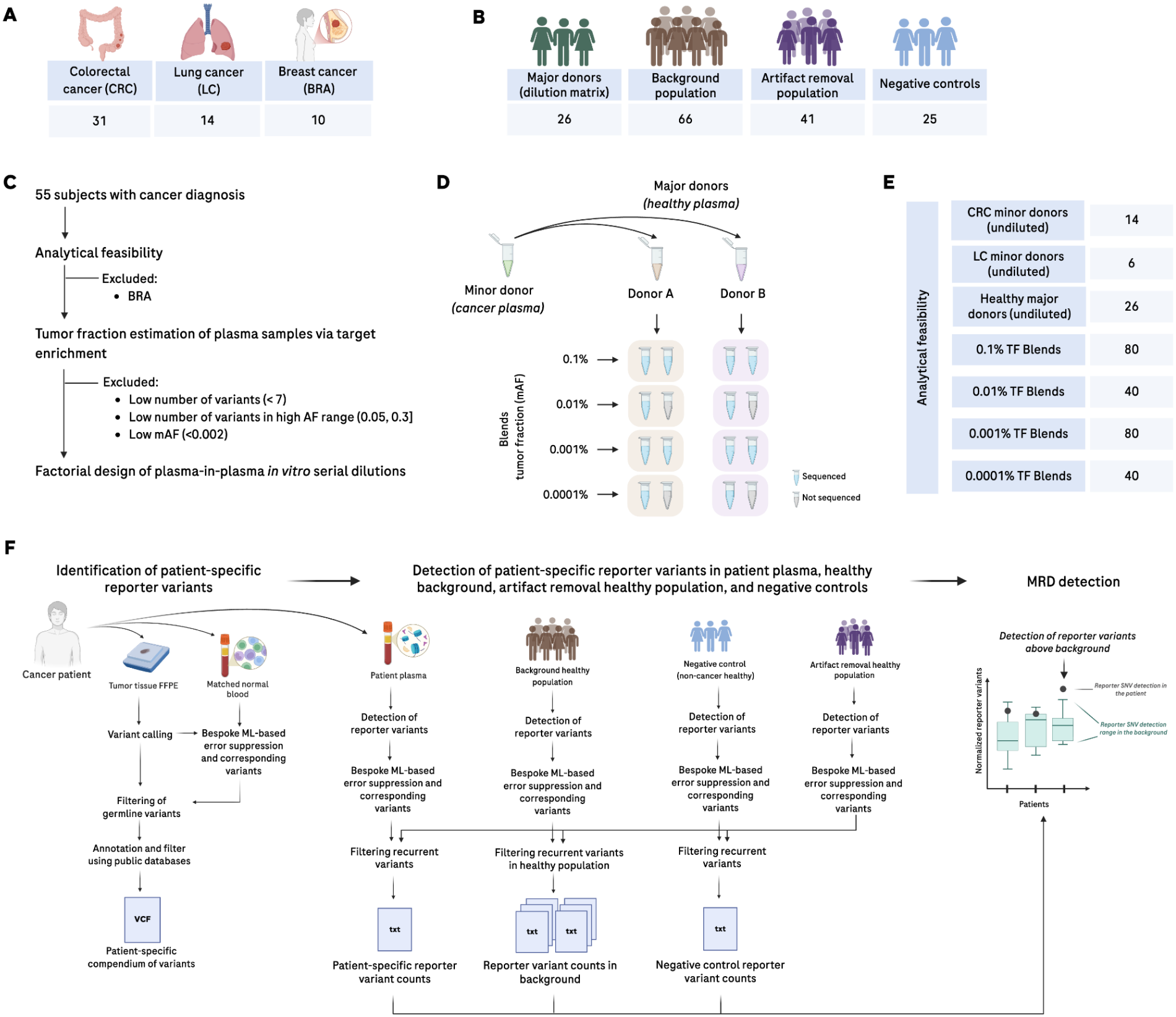
Study design describing the *in vitro* plasma-in-plasma serial dilutions experimental design and workflow. **A**. An overview of the 55 patients with cancer diagnoses used in the study. The table illustrates the number of colorectal cancer (CRC), lung cancer (LC), and breast cancer (BRA) subjects from whom tumor tissue (FFPE) and matched-normal blood samples were available. **B**. A set of healthy plasma samples was sequenced for multiple purposes: as a background population for noise estimation, as negative controls (blanks) to estimate assay specificity, and as an artifact removal population, which included the major donor samples used as the dilution matrix for serial dilutions. **C**. The exclusion criteria applied to the initial cohort to select appropriate samples for analytical feasibility included sample availability and specific variant characteristics (e.g., variant count, mean allele frequency). **D.** A plasma-in-plasma serial dilution was carefully designed for demonstrating analytical feasibility and lower limit of detection (LoD) of our tiMRD assay. Each minor donor was spiked into two unique major donors (healthy plasma). Each blend was represented by two technical replicates. At least one set of technical replicate blends from 10^-3^ (0.1%) to 10^-6^ (0.0001%) were sequenced. **E.** Distribution and composition of samples selected for the analytical feasibility study, detailing the number of undiluted cancer minor donors (CRC, LC) and healthy major donors used to create the tumor fraction (TF) blends, along with the total number of resulting blends at each dilution level (0.1% to 0.0001%). **F**. The bioinformatic pipeline was divided into three main stages. Identification of patient-specific reporter variants: Tumor FFPE and matched-normal blood from a cancer patient were processed through variant calling and a proprietary machine learning (ML)-based error suppression model. Germline variants and artifacts were filtered to create a patient-specific compendium of reporter variants (VCF). Detection of patient-specific reporter variants in plasma: The identified reporter variants were quantified in the patient’s plasma, as well as in the artifact removal and background healthy plasma cohorts, again applying ML-based error suppression and variant filtering. MRD estimation: The normalized count of patient-specific reporter variants are compared against the normalized count of reporter variants in the background healthy population. The assay is MRD-positive when the patient-specific signal exceeds the background noise; otherwise, it is MRD-negative.

### Sample Selection and Tumor Fraction Estimation by Target Enrichment

Cancer patients (minor donors) and healthy individuals (major donors) were first screened prior to selection for the plasma-in-plasma dilutions. Major donors were chosen based on the availability of large volumes and the absence of any quality control (QC) concerns. Minor donors were selected to have a high TF and an adequate number of somatic variants.

Maintaining an initially high TF in minor donors is essential for achieving reliable measurement precision and ensuring the accuracy of target TFs within the dilution series, as direct measurement of low TFs is not dependable.

To ascertain the tumour fraction of each cancer sample, 7-20 ng cancer cfDNA from plasma and 20-50 ng germline DNA from PBMCs were used to prepare libraries for target enrichment sequencing. Target enrichment was performed as described in Schuurbiers et al.^27^ using a proprietary custom oncology panel. Samples were sequenced to a minimum deduplicated depth of 2000x. PBMC samples were used for germline and CHIP (clonal hematopoiesis of indeterminate potential) variant subtraction. TF was estimated as the mean allele fraction (mAF) of SNVs present only in the plasma sample. Twenty cancer patients (14 CRC and 6 LC), with a sufficient number of somatic variants in neat plasma with mAFs ranging between 5% to 30%, were selected as minor donors for the plasma-in-plasma dilution series (Fig 1C).

### Making the Plasma-in-Plasma Dilution Series

To prepare plasma-in-plasma dilutions, 20 cancer patients (minor donors) and 26 healthy individuals (major donors) were used. Each minor donor DNA was spiked into two independent major donor DNA samples to achieve a tumour fraction of 1% (10^-2^) (Fig 1D). Thereafter, serial dilutions were created by adding more major donor plasma to achieve TFs of 0.1%, 0.01%, 0.001%, and 0.0001% (10^-3^, 10^-4^, 10^-5^ and 10^-6^, respectively). Technical duplicates were generated for every minor-major plasma blend. Both sets of minor-major plasma blends were sequenced for the 0.1% and 0.001% blends, while only one set of minor-major plasma blends were sequenced for the 0.01% and 0.0001% blends (Fig. 1D). Lastly, an independent set of healthy plasma (n = 106 unique samples) were sequenced for downstream analysis (Fig. 1B). This cohort comprised a background population (n=66), a negative control ( blank) set used to measure assay specificity (n=25) and an artifact removal set (n=41), the latter of which included the 26 healthy major donors. Minor-major plasma blends, unblended cancer (minor) and healthy (major) plasma samples, and all other healthy plasma were processed as described in section

Whole Genome Sequencing Library Preparation and Sequencing and achieved a mean coverage of 40x (Fig 1E).

### DNA Extraction and QC

FFPE tumor tissue DNA and matched germline DNA, from PBMC or buffy coat, were extracted using the KAPA NGS DNA Extraction Kit (Roche Sequencing Solutions, Pleasanton, CA, USA) and quantified using the Qubit 1X dsDNA High Sensitivity Assay kit (Thermo Fisher Scientific, Fremont, CA, USA). Tumor tissue underwent an additional quality assessment using the KAPA NGS FFPE DNA QC Kit (Roche Sequencing Solutions, Pleasanton, CA, USA) to assess the proportion of amplifiable DNA in the sample.

cfDNA was extracted from 4mL of plasma using a commercially available KingFisher Flex sample purification kit (Thermo Fisher Scientific, Fremont, CA, USA) and quantified using the Qubit 1X dsDNA High Sensitivity Assay kit (Thermo Fisher Scientific, Fremont, CA, USA). cfDNA quality and high molecule weight contamination was assessed via qPCR using a modified protocol of the KAPA NGS FFPE DNA QC Kit with custom cfDNA-specific primers (Roche Sequencing Solutions, Pleasanton, CA, USA).

### Whole Genome Sequencing Library Preparation and Sequencing

Genomic library preparation of FFPE tumor tissue DNA and matched germline DNA was performed from 2 ng germline DNA (0.2 uM KAPA Universal Adapters) and up to 1,010 ng tumor DNA (input adjusted according to measured Q-score, and 1 uM KAPA Universal Adapters) using the KAPA EvoPlus V2 Kit (Roche Sequencing Solutions, Pleasanton, CA, USA). All tumor samples underwent an additional repair step upfront of library preparation with the KAPA NGS FFPE DNA Polishing Kit (Roche Sequencing Solutions, Pleasanton, CA, USA) to reduce C>A errors caused by formalin fixation. cfDNA libraries were prepared from 2 ng cfDNA using the KAPA EvoPrep Kit (Roche Sequencing Solutions, Pleasanton, CA, USA) with 0.2 uM KAPA Universal Adapters. Input mass was adjusted to account for high molecular weight contamination measured by qPCR.

All libraries were amplified for 8 PCR cycles using the KAPA UDI Primer Mixes and KAPA HiFi HS Readymix (Roche Sequencing Solutions, Pleasanton, CA, USA). After PCR, libraries underwent a double 1x clean-up post PCR with KAPA HyperPure Beads to ensure removal of adapter dimers. Libraries were quantified using the Qubit 1X dsDNA High Sensitivity Assay kit (Thermo Fisher Scientific, Fremont, CA, USA) and Agilent High Sensitivity D1000 ScreenTape System (Agilent Technologies, Waldbronn, Germany).

All libraries were sequenced on NovaSeq 6000 instruments (Illumina, San Diego, CA, USA) using paired-end 150 bp read length to achieve a mean whole-genome coverage of approximately 40x. A pooling strategy was adopted to minimise any possible batch effects. Each sequencing pool contained a mixture of tumor, germline, and plasma samples from cancer patients, healthy donors, and *in vitro* minor-major plasma blends; and pools were sequenced across multiple Illumina NovaSeq S4 flow cells.

### WGS Adapter Trimming and Alignment

Raw FASTQ reads were adapter trimmed using Fastp (version 0.20.0; cut_window_size=5; qualified_quality_phred=20; length_required=30) (Chen et al.^28^). Per lane, trimmed reads were then aligned to the human reference genome (version hg38) using bwa mem (Li^29^), merged using sambamba (version 0.6.4) (Tarasov et al.^30^), sorted and filtered using samtools (version 1.9; exclude-flag=2828; min_MQ=30) (Li et al.^31^). Duplicate reads were marked using sambamba (version 0.6.4) (Tarasov et al.^30^). Multiple sequencing metrics were generated using various tools from the Picard suite (Broad Institute^32^) and depth of coverage was estimated using mosdepth (version 0.3.2; flag=3840; include-flag=2,F_flag_all_reads=2828; F_flag_dedup=3852; mapq=20).

### Analytical Workflow

A patient-specific compendium of high-confidence tumor SNVs (i.e., reporter variants) was identified using NeuSomatic (Sahraeian et al.^33^), followed by additional germline subtraction using matching PBMC or BC. This subtraction process utilized the proprietary machine learning (ML)-based error suppression model (described in detail below) to classify reads in the matched normal samples, ensuring that only true germline SNVs, and not technical artifacts, were identified and subsequently excluded from the tumor compendium. Each compendium was further denoised using the following filters: i) inclusion of SNVs found in COSMIC and TCGA (Chang et al.^34^, Zbyslaw et al.^35^, Forbes et al.^36^, Tate et al.^37^, Bamford et al.^38^), irrespective of the population allele frequency or germline filters described in (ii); ii) exclusion of single nucleotide polymorphisms (SNPs) with population allele frequencies (AF) greater than 0.001 in ExAC, dbSNP, gnomAD, 1000 Genomes Project, TopMed, as annotated by Nirvana (Stromberg et al.^39^); iii) exclusion of putative FFPE-related artifacts using FFPolish, a machine-learning based classifier (Dodani et al.^40^); iv) exclusion of SNVs located in highly repetitive, low complexity regions; v) exclusion of SNVs located in centromere (+/- 1MB) and MHC locus regions; and vi) exclusion of SNVs present in a curated “block list” of variants observed in two or more samples from an independent cohort of 41 healthy plasma (artifact removal population).

Each patient’s tumor-derived compendium was used to assess evidence of reporter variants in the following: i) patient’s plasma (undiluted, “neat”), ii) minor-major plasma blends, iii) negative control (blank) cohort of 25 healthy plasma samples, and iv) background cohort of 66 healthy plasma samples. The negative control cohort was utilized for assessing the specificity of the assay while the background cohort was utilized for assessing background noise rates for a given set of reporter variants when calculating the signal-to-noise ratio (see below). No healthy plasma samples were shared between negative control, background, and artifact-removal (block list) populations (Fig 1B).

Reads overlapping reporter variants were processed using a proprietary ML error suppression model. The model independently evaluates each read (R1 and R2) rather than the integrated fragment to classify it as either non-artifactual or artifactual (e.g., with one or more SNVs resulting from sample handling, library preparation, sequencing errors). Because the model assesses the integrity of the individual read rather than the specific SNV, the classification applies to the entire read. Consequently, any read flagged as artifactual is discarded regardless of the number or type of variants it may harbour. For a reporter variant to be retained for downstream analysis, it must be supported by a concordant read pair in which both R1 and R2 are independently classified as non-artifactual.

The normalized number of detected variants (*d_i_*) for sample *i* was determined as the number of reporter SNVs with qualifying read support divided by the total qualifying number of reads covering all reporter SNV loci. The signal-to-noise ratio was calculated using the z-score, *z_i_ = (d_i_- μ_h_) / σ_h_*, where *μ_h_* and *σ_h_* are the mean and standard deviation of *d* estimated from the background cohort of 66 healthy plasma samples. A sample was classified as ctDNA-positive if *z_i_* was greater than a predefined threshold; otherwise, it was classified as ctDNA-negative. The threshold value (of 1.65) was established on the negative control cohort of 25 healthy plasma samples to achieve a specificity of approximately 95%. Z-scores were calculated for each plasma sample, and the threshold z-score was applied to classify samples as ctDNA-positive or ctDNA-negative.

Specificity was calculated as the assay negativity rate - the proportion of measurements yielding a ctDNA-negative result - across all combinations of patient-specific reporter variant sets and healthy blank samples. To ensure high diagnostic confidence, the detection threshold was established to achieve a target specificity of approximately 95%, whereby each negative control sample was correctly classified as ctDNA-negative when assessed against all patient-specific reporter variant sets. Sensitivity at each dilution level was calculated as the assay positivity rate across measurements of all patients of each specific cancer type, including all the replicates that were sequenced and passed QC. Confidence intervals for analytical sensitivity and specificity were estimated using the Clopper-Pearson method.

Linearity of signal-to-noise (z-score) with targeted TF at or above the LoD (z-score ≥ 1.65) was quantified using a linear mixed model for neat and blended plasma (targeted TF ≥ 0.001%). In the mixed model, the fixed effect was the estimated AF for neat plasma or the targeted TF for plasma blends, while the random effect was the patient identifier (patient ID); z-score and TF were log-transformed.

To evaluate the robustness of the z-scores between technical replicates, a variant component analysis was performed by utilizing a hierarchical linear mixed-effects model for blended plasma samples (targeted TF ≥ 0.001%) at or above the LoD (z-score ≥ 1.65). In this framework, patient ID and dilution factor were treated as independent random factors in order to partition the total observed variance in the log-transformed z-score to patient ID, dilution factor (a proxy for tumor fraction), and residual variability; with the latter representing noise between technical replicates. The Intraclass Correlation Coefficient (ICC) was calculated to measure replicate reproducibility by determining the proportion of variance explained by the patient ID and dilution factor. A high ICC (approaching 1.0) demonstrates that the vast majority of the data’s variability is driven by the modeled covariates (patient-to-patient variability and dilution factor), while the contribution of noise across technical replication remains negligible.

## Results

We evaluated our tiMRD assay in 55 neat cancer plasma samples from patients with breast (n=10), lung (n=14), and colorectal (CRC; n=31) cancer (Extended Data Fig 2). Using a 95% specificity threshold (see “Analytical Workflow”), the assay achieved an overall sensitivity of 93% (51/55; 95% CI: 82.4–98.0%), with 80% sensitivity in breast (8/10; 95% CI: 44.4–97.5%), 86% sensitivity in lung (12/14; 95% CI: 57.2–98.2%) cancer cohorts, and 100% (31/31; 95% CI: 88.8–100.0%) in the CRC cohort. Notably, normalized detected variant (*d*) values for all samples with ctDNA-positive classification in the LC and CRC cohorts exceeded those observed in all 66 healthy background samples, demonstrating a robust cancer-specific signal.

The detection limit and the analytical sensitivity and specificity of our tiMRD assay were rigorously assessed using an *in vitro* plasma-in-plasma serial dilution experiment (Fig. 1C-E). The complex design of this experiment effectively mirrored the heterogeneity observed in solid tumors and clinical plasma specimens. Consequently, our findings require minimal adjustments for real-world interpretation, allowing for a direct understanding of the results.

The specificity of our tiMRD assay was established using an independent negative control population (n=25, Fig 1B). For CRC, 25 negative control samples were tested against each of the 14 CRC patient-specific SNV compendia (350 comparisons), resulting in an overall specificity of 95% (333/350; 95% CI: 92.3–97.1%). For LC, 25 negative control samples were tested against each of the 6 LC patient-specific SNV compendia (150 comparisons), resulting in an overall specificity of 97% (146/150; 95% CI: 93.3–99.3%).

Within the dilution series based on 20 patients, our tiMRD assay achieved 100% sensitivity for detecting ctDNA in undiluted patient plasma (i.e., neat) and plasma-in-plasma blends with targeted TF of 0.1% and 0.01% for both CRC and LC (95% specificity). At the targeted TF of 0.001%, the assay achieved robust sensitivities of 70% (39/56; 95% CI: 55.9–81.2%) and 54% (13/24; 95% CI: 32.8–74.4%) for CRC and LC, respectively (Table 1). Within the high-confidence detection range (neat through 0.001% TF), the assay achieved aggregate sensitivities of 89% (137/154; 95% CI: 82.9–93.4%) and 83% (55/66; 95% CI: 72.1–91.4%) for CRC and LC, respectively (Table 1).

**Table 1.** Sensitivity and specificity, with 95% confidence intervals, for blank, blend and neat samples across the dilution series.

| **Minor donor plasma** | **Dilution** | **ctDNA+** | **ctDNA-** | **Specificity (%)** | **Sensitivity (%)** | **95% CI** |
|---|---|---|---|---|---|---|
| Colorectal cancer | Blank* | 17 | 333 | 95 |  | 92.3–97.1% |
|  | NEAT | 14 | 0 |  | 100 | 76.8–100.0% |
|  | 0.10% | 56 | 0 |  | 100 | 93.6–100.0% |
|  | 0.01% | 28 | 0 |  | 100 | 87.7–100.0% |
|  | 0.001% | 39 | 17 |  | 70 | 55.9–81.2% |
|  | 0.0001% | 11 | 17 |  | 39 | 21.5–59.4% |
|  | NEAT & Blends | 137 | 17 |  | 89 | 82.9–93.4% |
| Lung cancer | Blank* | 4 | 146 | 97 |  | 93.3–99.3% |
|  | NEAT | 6 | 0 |  | 100 | 54.1–100.0% |
|  | 0.10% | 24 | 0 |  | 100 | 85.8–100.0% |
|  | 0.01% | 12 | 0 |  | 100 | 73.5–100.0% |
|  | 0.001% | 13 | 11 |  | 54 | 32.8–74.4% |
|  | 0.0001% | 2 | 10 |  | 17 | 2.1–48.4% |
|  | NEAT & Blends | 55 | 11 |  | 83 | 72.1–91.4% |

\* Each set of patient-specific tumor variants were searched for in each Blank sample, which generated 350 and 150 data points for the colorectal cancer and lung cancer datasets, respectively.

We observed an almost perfect linear correlation between z-score and the targeted TF for neat and blends in both CRC (Fig. 2A; conditional R^2^ = 0.96, marginal R^2^ = 0.80, p < 0.001) and LC (Fig. 2B; conditional R^2^ = 0.95, marginal R^2^ = 0.77, p < 0.001). These results demonstrate the quantitative nature of our WGS-based tiMRD assay: 77% to 80% of the variance in measured signal across samples was explained solely by the target ctDNA fraction (TF, fixed factor in the model), with donor-to-donor variation (random factor in the model) accounting for 16% to 18% of the observed variance (i.e., the difference between condition and marginal R^2^). The 16% to 18% largely resulted from the inherent uncertainty associated with the initial estimation of the TF in the neat samples. This was confirmed by the high R^2^ values (mean = 0.96, standard deviation = 0.05) when we performed regressions for neat and blend samples derived from each of the 20 patients independently. Furthermore, variance component analysis revealed that patient ID and dilution factor variation accounted for 97.5% of the total variance, while technical replicate error (residual variance) accounted for only 2.5%. This high level of precision was reflected in an ICC of 0.98, confirming that our scoring method is highly robust and reproducible.

**Figure 2.**
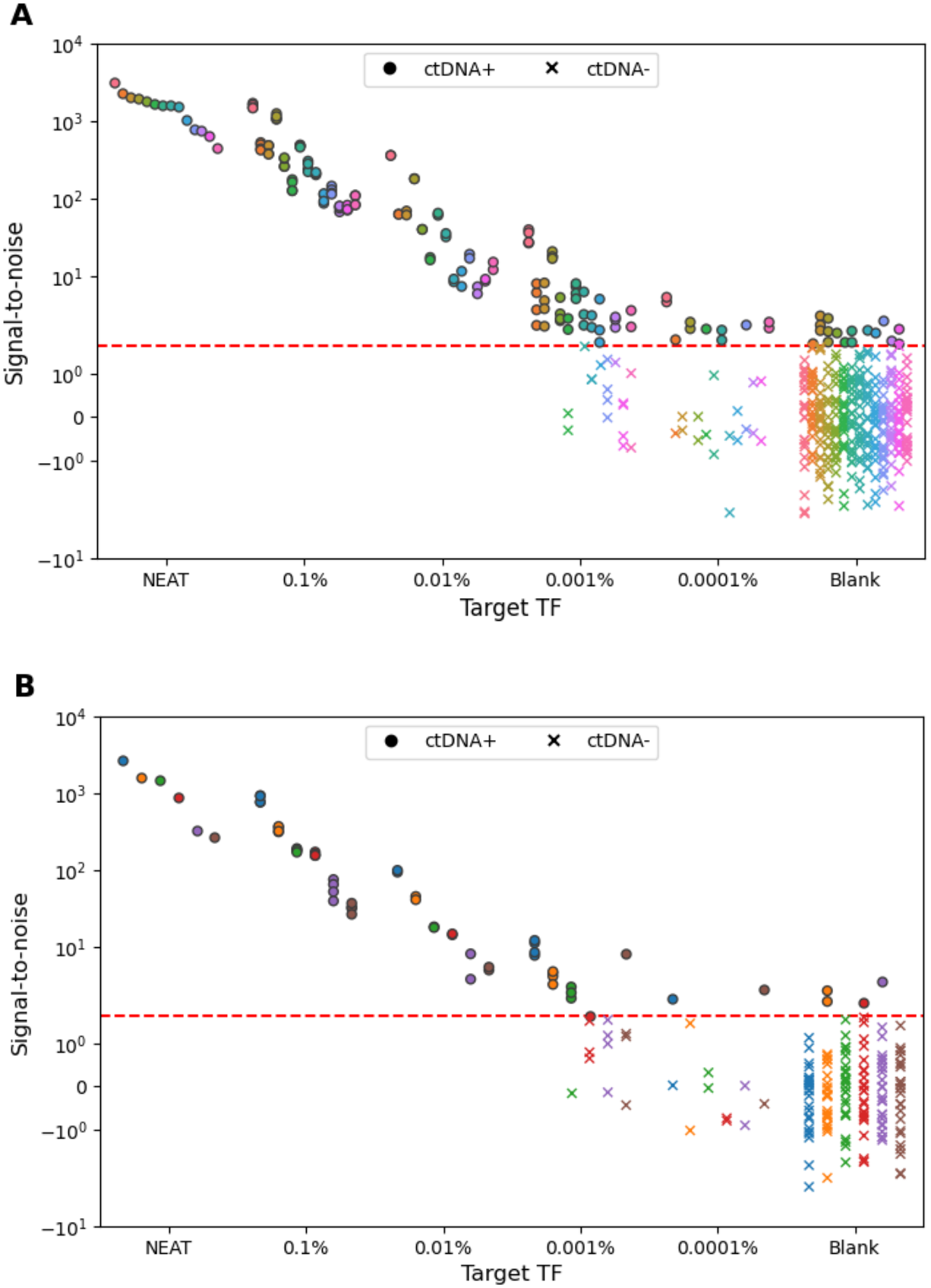
**A**. ctDNA signal-to-noise for neat plasma, plasma-in-plasma blends at targeted TF of 0.1%, 0.01%, 0.001%, 0.0001% and 25 healthy “Blank” samples for 14 CRC patients; each color represents a different patient. Signal-to-noise is the z-score calculated from comparing the normalized detected variant counts in a sample against 66 background healthy donors. Samples with z-score greater than the cutoff (red dotted line) are ctDNA positive (ctDNA+) and otherwise are ctDNA negative (ctDNA-). A z-score cutoff of 1.65 was selected to set the specificity to be near 95%. There was strong linearity between z-score and TF (linear mixed model: conditional R^2^ = 0.96, marginal R^2^ = 0.80, p < 0.001). **B**. ctDNA signal-to-noise for neat plasma, plasma-in-plasma blends at targeted TF of 0.1%, 0.01%, 0.001%, 0.0001% and 25 healthy “Blank” samples for 6 LC patients. Similar to CRC, a z-score cutoff of 1.65 was selected to set the specificity to be near 95%. There was strong linearity between z-score and TF (linear mixed model: conditional R^2^ = 0.95, marginal R^2^ = 0.77, p < 0.001)

The VAF of the overlapping variants called between targeted deep sequencing and WGS in neat samples were close, with a Pearson’s correlation coefficient 0.87 (P = 4.8 x 10^-30^) for CRC and 0.94 (P = 4.3 x 10^-9^) for LC (Extended Data Fig 1), confirming the accuracy of initial TF estimates in neat samples. No correlation was observed between shuffled targeted deep sequencing VAFs and WGS VAFs across all variants, with a Pearson’s correlation coefficient of -0.08 (P = 0.45) for CRC and 0.08 (P = 0.75) for LC.

## Discussion

We presented the development and systematic validation of our tiMRD assay, an assay that leverages WGS to detect SNV-based ctDNA signatures with high sensitivity. The analytical LoD of our tiMRD assay was rigorously determined using an *in vitro* plasma-in-plasma serial dilution experiment. Unlike previous studies relying on genetically uniform cell lines, our plasma-in-plasma dilution series utilized samples from 20 unique donors, thereby incorporating the innate clonal heterogeneity of solid tumors and the biological complexity inherent in clinical plasma specimens, complexities that are not captured by *in silico* or cell line dilution experiments. Our findings translate with minimal adjustment to real-world settings, enabling direct interpretation. We established a LoD of 10^-5^ (0.0001%) for CRC and LC. Our findings showed that a WGS-based, SNV-only approach can overcome significant challenges in cfDNA analysis, namely low-tumor burden and low abundance of ctDNA in plasma samples, to serve as a robust tool for noninvasive MRD monitoring.

The analytical sensitivity of our tiMRD assay is a key advancement. It is a challenge to reliably detect MRD in solid tumor cancers due to their heterogeneous nature. Our tiMRD assay utilizes WGS to overcome the sparsity of ctDNA in low TF settings by tracking thousands to tens of thousands of SNVs across the cancer genome. Our tiMRD assay eliminates the requirement for personalized hybrid-capture panels, reducing costs and turnaround time. Furthermore, our cfDNA workflow was optimized for an input of 2ng, which is significantly lower than that required by competing MRD assays (Northcott et al.^23^, Labrousse et al.^24^), enabling reliable MRD detection from limited plasma volumes and improving feasibility in low-yield clinical samples.

To our knowledge, this study is the largest systematic validation of a tumor-informed WGS assay using *in vitro* plasma-in-plasma dilution series experiment (n = 240). Rather than cell-line blends, plasma-in-plasma blends maximize the commutability of our assay performance to real-world clinical samples. Our tiMRD assay showed reliable MRD detection at low ctDNA TFs of 1 cancer fragment out of 100,000 (10^-5^, 0.001% TF), across different disease ontologies while achieving a specificity of >95% (sensitivities of 70% and 54% at 10^-5^ for CRC and LC, respectively; Fig. 2, Table 1). The strong linear relationship between the targeted TF and the z-score metric demonstrated that MRD detection was accurate relative to the real signal available in both the colorectal (R^2^ = 0.96) and lung cancer (R^2^ = 0.95) dilution series. Finally, the observed low variability of z-scores between technical replicates for ctDNA-positive samples further indicated robustness of the validation.

A recent study by Labrousse et al.^24^ provides the most direct comparison to our work, having applied the NeXT Personal MRD assay to patient plasma-in-plasma blends while tracking SNVs from tumor-informed custom panels and a fixed set of clinically relevant variants. With their plasma-in-plasma blends (n = 126) across 7 patients, they achieved a sensitivity of 87.5% for samples diluted to TFs of 10^-5^ at a specificity of 94%, which is comparable to results generated by our tiMRD assay. The lower sensitivity of our tiMRD assay may be attributed to the lower cfDNA input mass of 2ng (most samples in the Labrousse study exceeded 5 ng input) and the variability associated with using a larger number of patients (20 patients used in our feasibility versus only 7 patients reported in Labrousse et al.^24^).

Sethi et al.^25^ assessed the performance of their Signatera MRD assay on a dilution series generated from dilutions of three cell lines. For dilutions at TF of 2.5 to 5 x 10^-5^, they reported sensitivity between 44 to 71%, which is comparable to results generated by our tiMRD assay. Our study achieved this by using a robust plasma-in-plasma dilution series experiment, and included various biological complexities that are lacking in cell-line blends.

Among 55 neat cancer plasma samples, our tiMRD assay classified 4 neat cancer plasma samples as ctDNA-negative, all of which had very few detected reporter variants in the plasma (BRA8: 5, BRA10: 8, LUN13: 16, LUN14: 4) (Fig 2A,B). The Roche KAPA NGS FFPE DNA QC Kit assesses sample quality by comparing the relative amplification of two qPCR assays to reveal the sample’s normalized quality score (Q-score), which can be compared to a QC PCR DNA Standard of known quantity as an indicator of the sample’s quality. A Q-score of less than 0.2 is considered low quality FFPET DNA and less than 0.04 is considered unusable (Roche KAPA NGS FFPE DNA QC Kit). Additionally, low Q-scores may generate poorer sequencing coverage and, to mitigate this effect, the amount of input DNA needs to be appropriately adjusted (Roche KAPA NGS FFPE DNA QC Kit).

A majority of our patients (44/55 or 80%) were characterized by low quality or unusable FFPET tumor tissue. However, 91% (40/44) were still correctly classified, attesting to the strength of the assay. Among the four plasma samples classified as ctDNA-negative, the tumor tissue Q-scores of two were considered “low quality” (BRA10: 0.12, LUN14: 0.19), while the remaining two were considered “unusable” (BRA8: 0.013; LUN13: 0.014). All four ctDNA-negative samples were characterized by relatively low counts of tumor-derived high-confidence somatic variants relative to the cohort median of 9,417 (BRA8: 897; LUN13: 5,885; BRA10: 3,717, LUN14: 3,773). The FFPET BAM deduplicated mean coverages were severely deficient in BRA8 (10x), LUN13 (15x) and BRA10 (24x; high duplication rate of 36%). BRA8 showed a highly degraded genomic profile (median insert size of 64 bp; 89% of fragments <= 100 bp) and had a very low biological tumor percent of 5%. LUN13 had a similarly degraded genomic profile (median insert size of 77 bp; 74% of fragments <= 100 bp) in addition to extreme outlier amplification bias (AT dropout of 16.63% vs a cohort average of 5.88%). Consequently, the lack of depth compounded with poor quality DNA profiles resulted in a compromised, incomplete baseline fingerprint for these three patients. In contrast, LUN14 had reasonable coverage (32x) and maintained excellent library quality with minimal degradation, suggesting that the low baseline variant count was driven by true low tumor burden biology. As the plasma of LUN14 was collected post-treatment, our result supports the notion that therapeutic intervention reduced the ctDNA signal below the assay’s LoD.

We demonstrated that our tiMRD assay is a highly sensitive and specific diagnostic assay. It holds significant promise for clinical studies and patient care by enabling personalized and precise cancer management. The reliable and robust detection of ctDNA at low TFs down to 0.001% indicates the potential for use in early detection of residual disease post-treatment, guiding crucial decisions on escalating, de-escalating or switching therapy, and providing early warning of potential relapse. Overall the competitive performance, low cfDNA input mass, combined with not requiring the generation of bespoke panels makes our tiMRD assay highly applicable for MRD monitoring.

**Extended Data Fig 1.**
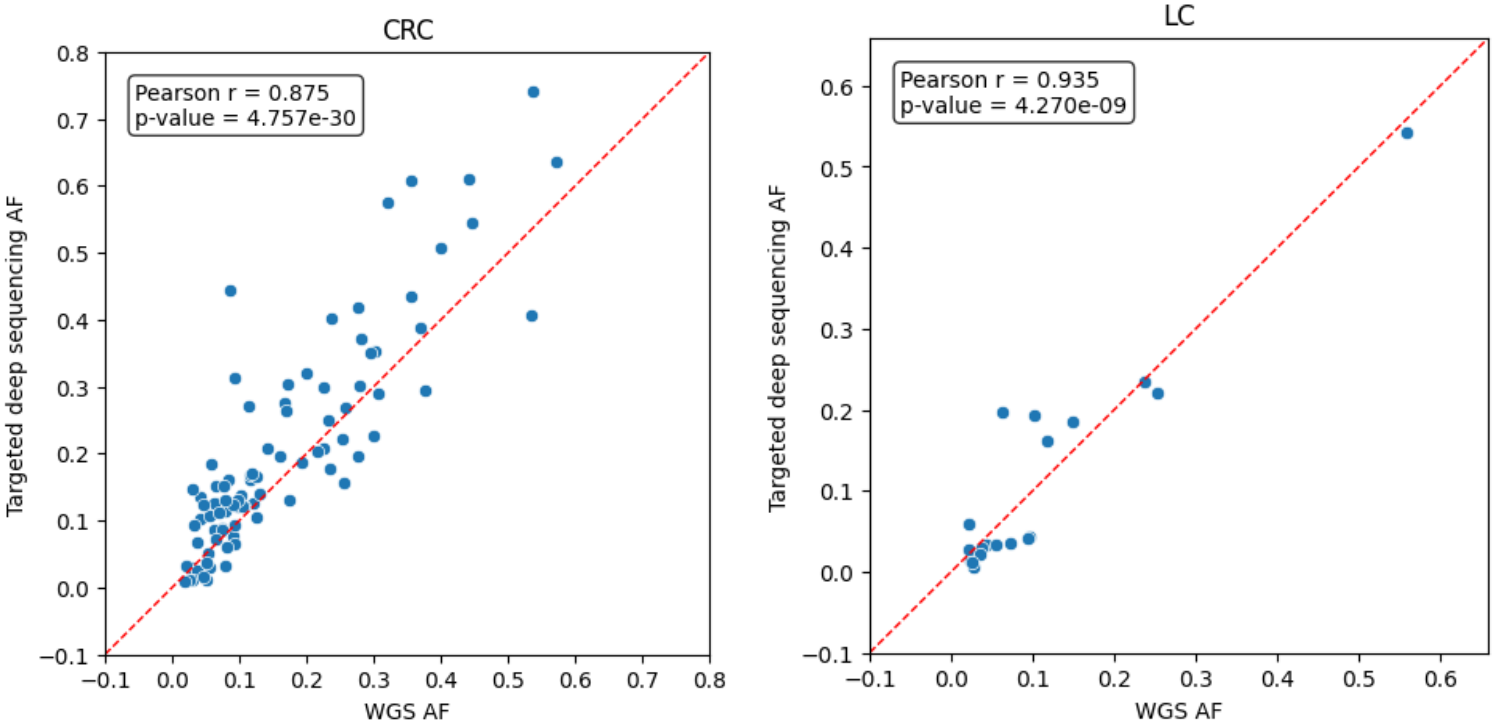
Scatterplot displaying the allele frequencies (AF) of individual SNVs detected from 14 CRC and 6 LC patient neat plasma using whole genome sequencing (WGS) and targeted deep sequencing (using a custom oncology panel). The red dashed line indicates the one-to-one line.

**Extended Data Fig 2:**
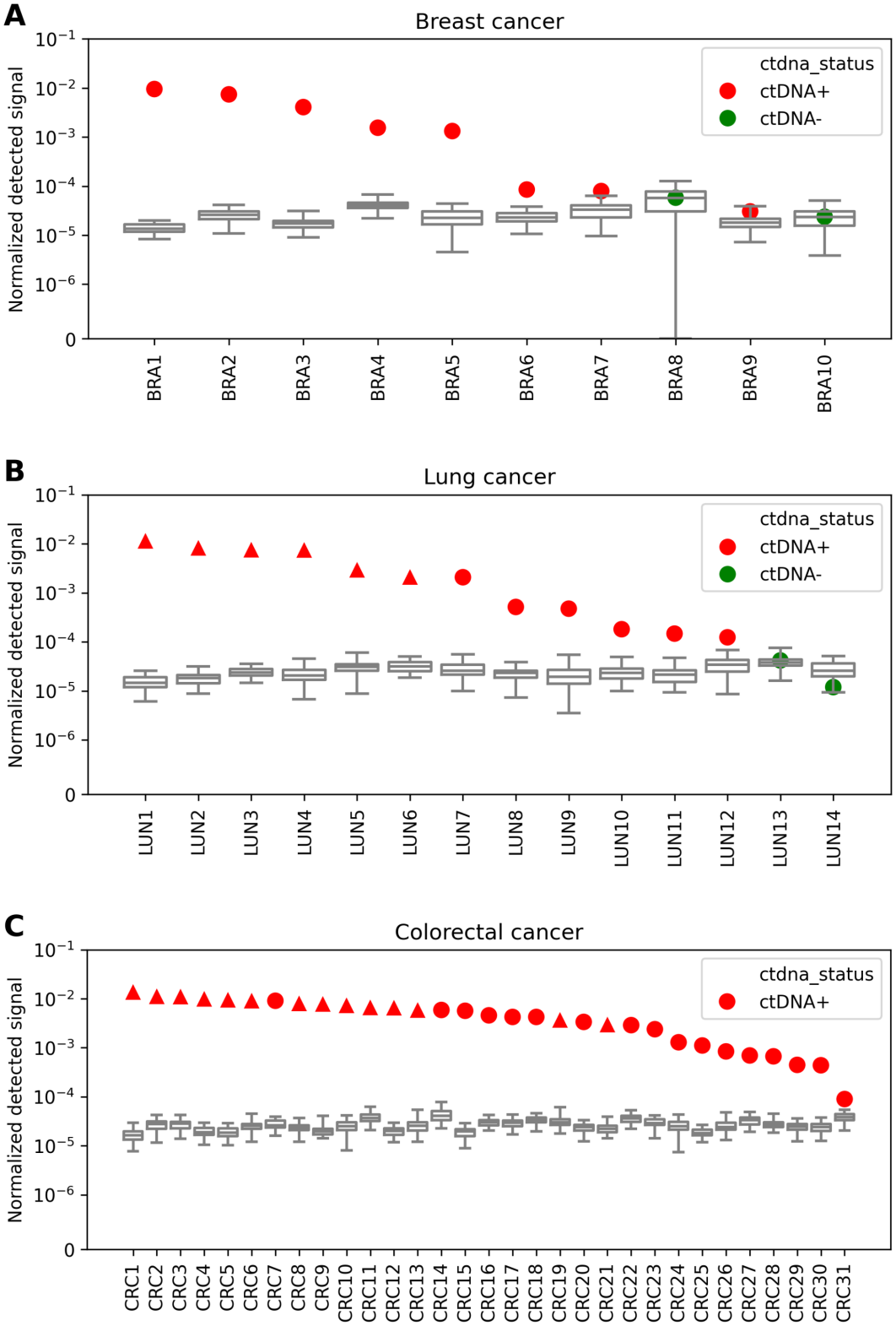
Normalized number of detected variants, *d*, for neat cancer plasma samples. Panels show data from (**A**) breast cancer, (**B**) lung cancer and (**C**) colorectal cancer patients. For each patient’s compendium of reporter variants, the point (circle or triangle) shows value of *d* (y-axis) from their cancer plasma samples, while the box shows the distribution of *d* in a cohort of 66 healthy plasma. Cancer plasma samples are colored by predicted ctDNA status (green = ctDNA-, red = ctDNA+), respectively, based on their z-score values. Triangle indicates that the patient’s plasma was utilized in the analytical feasibility experiment.

**Extended Data Table 1.** Demographics of the study cohort population. The total study population consists of 187 subjects, including 55 cancer patients [colorectal (n=31), lung (n=14), and breast (n=10)] and 132 healthy individuals.

|  |  |  | Analytical feasibility | Clinical validation |
|---|---|---|---|---|
| Total subjects, N, (%) |  |  | 152 (81.3) | 35 (18.7) |
| Mean age, years |  |  | 56.9 | 58.5 |
| Median age, years |  |  | 57.0 | 61.0 |
| Gender, n (%) | Female |  | 88 (47.1) | 25 (13.4) |
|  | Male |  | 63 (33.7) | 10 (5.3) |
|  | Unknown |  | 1 (0.5) | - |
| Ethnicity, n (%) | Asian |  | 2 (1.1) | - |
|  | Black |  | 7 (3.7) | - |
|  | Chinese |  | 27 (14.4) | 12 (6.4) |
|  | Eurasian |  | 1 (0.5) | 1 (0.5) |
|  | Hispanic or Latino |  | 24 (12.8) | - |
|  | Malay |  | 1 (0.5) | 3 (1.6) |
|  | Not Hispanic or Latino |  | 44 (23.5) | - |
|  | Unknown |  | 7 (3.7) | 18 (9.6) |
|  | Vietnamese |  | 1 (0.5) | - |
|  | White |  | 38 (20.3) | - |
| Smoking history, n (%) | Current cigarette |  | 8 (4.3) | - |
|  | Previous use |  | 6 (3.2) | - |
|  | Never used |  | 33 (17.6) | - |
|  | Unknown |  | 105 (56.1) | 35 (18.7) |
| Alcohol history, n (%) | Yes |  | 27 (14.4) | - |
|  | No |  | 30 (16.0) | - |
|  | Unknown |  | 95 (50.8) | 35 (18.7) |
| Disease status, n (%) | Cancer |  | 20 (10.7) | 35 (18.7) |
|  | Healthy |  | 132 (70.6) | - |
| Cancer type, n (%) | Colorectal cancer |  | 14 (7.5) | 17 (9.1) |
|  | Lung cancer |  | 6 (3.2) | 8 (4.3) |
|  | Breast cancer |  | - | 10 (5.3) |
| Cancer treatment timepoint, n (%) | Colorectal cancer | Pre | 6 (3.2) | 1 (0.5) |
|  |  | Post | 8 (4.3) | 16 (8.6) |
|  | Lung cancer | Pre | 6 (3.2) | 7 (3.7) |
|  |  | Post | - | 1 (0.5) |
|  | Breast cancer | Pre | - | 1 (0.5) |
|  |  | Post | - | 9 (4.8) |
| Cancer tumor stage (AJCC), n (%) | I |  | - | - |
|  | II |  | - | 1 (0.5) |
|  | III |  | 1 (0.5) | 6 (3.2) |
|  | IV |  | 19 (10.2) | 21 (11.2) |
|  | Unknown |  | - | 7 (3.7) |
|  | None |  | 132 (70.6) | - |

## Acknowledgements

This study was funded and conducted by Roche Sequencing Solutions in collaboration with the Genome Institute of Singapore (GIS), Agency for Science, Technology and Research (A*STAR). Employees of Roche Sequencing Solutions and GIS/A*STAR, who are co-authors on this manuscript, had roles in study design, data collection and analysis, and preparation of the manuscript. The authors extend their gratitude to Ehsan Tabari (formerly of Roche Sequencing Solutions) for his foundational role in MRD design, and Hai Lin (formerly of Roche Sequencing Solutions) for cloud-based pipeline implementation and initial sample feasibility assessments.

## Author Contributions

M.L. contributed to study design, bioinformatics/software development, data analysis, validation, and writing. E.H. contributed to bioinformatics/software development, data analysis, validation, writing, and visualization. S. Saelee and G.G. contributed to methodology/assay development and writing. H.K., S.N., and J.S. contributed to methodology/assay development. N.G. contributed to study design, bioinformatics/software development, data analysis, writing, and visualization. H.A. contributed to study design, data analysis, and writing. M.H. contributed to data analysis and validation. Y.W. contributed to data analysis, validation, and writing. M.K. and S. Sahraeian contributed to bioinformatics/software development and data analysis. P.M.W. contributed to cohort selection, sample logistics, and data management. L.N.L., T.Q., D.O., and Y.T.L. contributed to sample logistics and data management. A.G.H.H., P.P.S.Y., and G.T.T. contributed to sample logistics. A. Teh and L.Y.W. contributed to sample selection and sample logistics. N.Y.P.H. contributed to sample processing. A. Tan, Y.S.Y., D.T., and I.T. contributed to cohort selection. M.M. and J.P. supervised the work. A.S. contributed to cohort selection and supervised the work. S.U. supervised the work and administered the project. D.K. supervised the work and administered the project.

## Data Availability

The whole genome sequencing (WGS) data generated in this study contain potentially identifiable human genomic information and cannot be made publicly available. These data are being deposited in the European Genome-phenome Archive (EGA) under controlled access. The project accession number will be provided upon release. In the interim, inquiries regarding data access may be directed to Anders Skanderup and the corresponding author, Dinesh Kumar.

